# Evaluating the robustness of five upper-limb endpoints in the HOPE-3 Duchenne muscular dystrophy trial: a census of 913 re-analyses

**DOI:** 10.64898/2026.12.01.26369394

**Authors:** Adam J. Sullivan, Nathaniel J. Hogan, Bishoy Garis

**Affiliations:** Capricor Therapeutics, San Diego, CA, USA

**Keywords:** Duchenne muscular dystrophy, influence diagnostics, mixed model for repeated measures, pre-specification, robustness, sensitivity analysis

## Abstract

In HOPE-3, upper-limb function declined less over 12 months on deramiocel than on placebo. The pre-specified difference in percent change on the Performance of the Upper Limb 2.0 total score was 4.55 percentage points (95% CI 0.47 to 8.63; p = 0.029). After the primary result was known, we ran 360 alternative analyses and 553 refits that left out one patient or one pooled site group, across five upper-limb results including hand-to-mouth function assessed with the Duchenne Video Assessment Eat 10 Bites task. All 903 refits that returned an estimate favored deramiocel, and every estimate stayed within the pre-specified 95% confidence interval for its result. On the primary endpoint, 169 of 190 refits (89%) remained significant, and seven covariance specifications gave estimates from 4.40 to 4.65 percentage points. Across the four results that were significant or nominally significant, 682 of 720 refits (95%) kept p below 0.05. Of the 21 primary refits that did not, 11 changed how we used the records of two patients questioned during FDA review. Both rules were in the analysis plan from version 1.7 on, and sixteen alternatives to them gave primary estimates from 2.87 to 4.70 percentage points. On total-score change in points, where the pre-specified p was 0.0503, 77 of 193 refits took it below 0.05. Some refits crossed p = 0.05 on every result, mostly on the two total-score analyses, when both patients’ records were changed, or when a pooled site group was removed. No estimate left its pre-specified interval, and by the definition of the companion paper none of the five results was fragile.

**Plain language summary:** HOPE-3 tested deramiocel against placebo in 106 boys and young men with advanced Duchenne muscular dystrophy. Over a year, those on deramiocel lost less arm function on average than those on placebo. At the FDA advisory committee, members called the trial’s results fragile, meaning that they might depend on how the data were analyzed. We went back to the same trial data and re-ran the analysis 913 ways across five results for arm and hand function. Ten of the 913 were rank tests that give only a p-value; all 903 that estimated the size of the benefit favored deramiocel, and every estimate stayed within the confidence interval of the original analysis. Changing the statistical method changed the answer very little. The plan for analyzing the trial was revised several times. When we applied the statistical model from each version of the plan to the same data, the results were nearly the same. Some patients on deramiocel missed the final visit. When we assumed they had done no better than patients on placebo, the result was nearly the same. We also left out each of the 105 patients in turn, and the main result stayed statistically significant 104 times. Overall, the main result stayed significant in about nine out of ten of the ways we re-ran it. The size of the benefit changed most when we changed how two patients’ records were used or left out a whole group of study sites. The benefit was smaller in some of these analyses and larger in others, and it favored deramiocel in all of them. On the elbow-level and hand-to-mouth measures, the results stayed statistically significant in more than 95% of re-analyses.

## 1. Introduction

In HOPE-3, upper-limb function declined less over 12 months on deramiocel than on placebo. The estimated difference on the primary endpoint was 4.55 percentage points (95% CI 0.47 to 8.63; p = 0.029; McDonald et al. 2026). When another model fitted to the same patients takes p above 0.05, the estimated difference could be smaller, the standard error could be larger, or both could have changed. The p-value does not tell us which of these happened, so for every refit we report the estimate and its confidence interval beside the pre-specified ones.

At the July 2026 FDA advisory committee meeting on the application for deramiocel in Duchenne muscular dystrophy cardiomyopathy, members questioned whether the trial’s results depended on how missing data were imputed and on one or two patients. One member applied the word fragile to both the cardiac and the upper-limb results. The agency’s statistical review raised the same concern about missing data, and a separate concern that the analysis plan had changed late. Asked about the plan changes, the agency’s senior statistician described the open issue as “more of a robustness question than a prespecification question” (FDA 2026). We follow that framing. This paper does not try to establish which version of the analysis plan is the correct one, and it does not examine why the plan was revised. It takes the statistical and data-handling choices together and reports what each did to the five skeletal-muscle upper-limb results. If the result depends on how missing data were handled, handling them another way should change the estimate. If it depends on one or two patients, leaving each one out should show it. Four results come from the PUL 2.0 total and mid-level scores, each measured on two scales. The fifth is hand-to-mouth function assessed with the Duchenne Video Assessment Eat 10 Bites task.

HOPE-3 randomized 106 patients. In advanced Duchenne muscular dystrophy, few patients are eligible for a given trial and not all live within reach of a study center. Those constraints matter when judging what can be learned from one trial in a rare disease (Romitti et al. 2015; Crisafulli et al. 2020; FDA 2023).

We chose to fit the alternatives, and after the primary result was known we compared each refit with the analysis specified for that result before unblinding. We recorded which arm the estimate favored, whether it fell outside the original 95% interval and whether p crossed 0.05. The companion paper describes the stress test, the counting rule and the ballast package we used to reproduce it (Sullivan 2026a; Sullivan 2026b).

## 2. The trial and the pre-specified analysis

HOPE-3 (NCT05126758) randomized 106 boys and young men with advanced Duchenne muscular dystrophy at 20 US sites: 54 to deramiocel and 52 to placebo (McDonald et al. 2026). The primary endpoint was percent change from baseline at Month 12 in the Performance of the Upper Limb 2.0 (PUL 2.0) total score. We call an analysis pre-specified if it was specified in the final analysis plan (version 3.0), signed on 24 November 2025, before treatment assignments were unblinded on 25 November 2025 (ICH 1998, Section 5.1). Because earlier versions of the plan specified different covariates and outcome scales, Section 4.1 fits the model from every version to the same data. The pre-specified mixed model for repeated measures (MMRM) included baseline score, randomization cohort, a progression covariate, pooled site group, treatment, visit and treatment by visit. It used a heterogeneous first-order autoregressive covariance and Satterthwaite degrees of freedom. On the 105 patients with at least one post-baseline assessment, the Month 12 contrast favored deramiocel by 4.55 percentage points (95% CI 0.47 to 8.63; p = 0.029).

Table 1 gives the five results in the order used in the report submitted to FDA. Four come from the PUL 2.0 (Mayhew et al. 2020), which scores 22 upper-limb items across shoulder, mid-level elbow and distal wrist-and-hand domains from 0 to 42 points (0 to 17 on the mid-level domain), with higher scores indicating better function: the total score and the mid-level domain each analyzed as percent change and as change in points. Within each pair we used the same patients and model; what changed was the response. The fifth result is hand-to-mouth function assessed with the Duchenne Video Assessment (DVA) Eat 10 Bites task. A lower DVA score is better, so a negative difference favors deramiocel. The primary endpoint was tested first. The plan then tested secondary endpoints in sequence, with the mid-level percent change third. The sequence stopped at the second step, so the mid-level percent change was not formally tested, and the other three results were not in the sequence. The mid-level domain on both scales and the DVA task had p below 0.05, and we call those three results nominally significant.

**Table 1.**
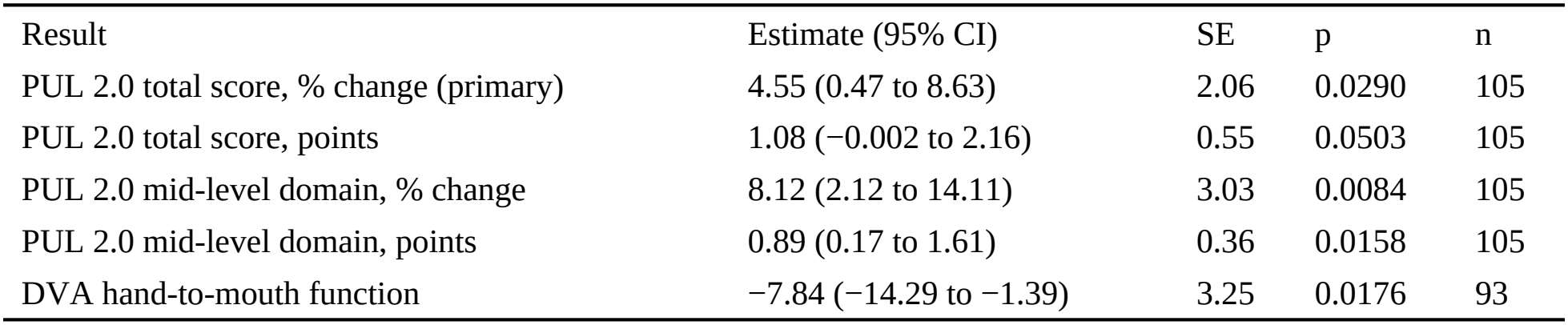
The five pre-specified analyses. Estimates are deramiocel minus placebo at Month 12 from the pre-specified MMRM; a negative DVA estimate favors deramiocel.

Reviewers questioned how the pre-specified analysis used two patients’ records. One patient started a prohibited therapy during the trial, which is a protocol deviation. From version 1.7 on, the analysis plan treats assessments after such a deviation as missing. Version 3.0 states this rule for prohibited therapy by name. The other patient discontinued after an adverse event. From version 1.7 on, the plan handles this under a composite strategy, which assigns the worst value observed at that visit in place of the missing assessment. We applied both rules as written and examined 16 alternatives to them in Section 4.3.

## 3. What we ran

### 3.1 The submitted census

We started with the pre-specified analysis for each result. We changed the covariance structure, how the standard error and degrees of freedom were calculated, and which covariates and model terms were included. We also crossed model choices in a grid and refitted the models of versions 2.0 and 3.0 of the plan. On the data side, we changed how the two contested records were handled, how baseline was defined, who entered the analysis and what we assumed about missing outcomes. Finally, we used other estimators and rank tests, reshuffled treatment allocation 20,000 times within randomization cohort, and left out each patient and each pooled site group in turn (Box 1). The first author began this analysis after the July 2026 advisory committee meeting, in response to the questions raised there. The sponsor later included it in an amendment to the application.

#### Box 1. Analyses included in the census

**Statistical decisions.** We kept the same patients and measurements and changed the covariance structure, covariates or method of inference.

**Versions of the plan.** The census includes refits of the models in versions 2.0 and 3.0. The model from every version is fitted to the same data in Section 4.1; those fits are not part of the census.

**Missing data.** We imputed missing outcomes under placebo-referenced assumptions, and alongside the census we lowered the imputed Month 12 values for patients on deramiocel in steps and recorded the estimate and p-value at each step.

**Each patient.** We left out one patient at a time and repeated the analysis.

**Each group of sites.** We left out each of the eight pooled site groups in turn. On the primary endpoint, this removed 11 to 16 patients at a time.

**The two contested patients.** We changed how we used their records, separately and together, and examined all 16 alternatives on the primary endpoint.

**The estimator.** We estimated the primary treatment difference six other ways.

**Chance allocation.** We reshuffled the treatment labels 20,000 times within randomization cohort and compared the resulting contrasts with the observed contrast.

Each comparison uses the analysis specified for that result before unblinding as its reference.

We do not count a fit that reproduces the pre-specified analysis or every step in a search such as the tipping analysis. Within the alternative analyses, a specification reached by two routes counts once. We report deletions separately. Ten alternative handlings exclude a patient and give the same fit as that patient’s deletion; each appears once in each category. With that counting rule, the census contains 360 alternative analyses and 553 deletions. Of the deletions, 513 remove a patient and 40 remove a pooled site group (Table 2). The alternatives comprise 125 grid refits, 77 contested handlings, 35 covariance choices, 32 estimator refits, 27 plan-version refits, 22 population or model-term changes, 15 tests without a model, 12 baseline definitions, 10 refits involving the further Month 12 assessment and 5 counted missing-data refits.

**Table 2.** The submitted census by result. A crossing puts the refit p-value on the other side of 0.05 from the pre-specified p-value. All 913 refits enter the crossing counts; only the 903 with an estimate enter the direction, interval and shift summaries. Shifts are in pre-specified standard errors. Labels follow the companion framework; marginal flags a pre-specified p between 0.025 and 0.10.

| Result | Refits (alternatives + patients + site groups) | Crossed 0.05 | Outside interval | Favored placebo | Estimate range, % of pre-specified | Largest shift (SE) | Label |
|---|---|---|---|---|---|---|---|
| PUL 2.0 total score, % change (primary) | 190 (77 + 105 + 8) | 21 | 0 | 0 | 58 to 133 | 0.92 | Sensitive, marginal |
| PUL 2.0 total score, points | 193 (80 + 105 + 8) | 77 (into significance) | 0 | 0 | 53 to 138 | 0.93 | Sensitive, marginal |
| PUL 2.0 mid-level domain, % change | 188 (75 + 105 + 8) | 4 | 0 | 0 | 65 to 128 | 0.95 | Sensitive |
| PUL 2.0 mid-level domain, points | 180 (67 + 105 + 8) | 5 | 0 | 0 | 63 to 137 | 0.91 | Sensitive |
| DVA hand-to-mouth function | 162 (61 + 93 + 8) | 8 | 0 | 0 | 69 to 125 | 0.74 | Sensitive |
| All five | 913 (360 + 513 + 40) | 115 | 0 | 0 | 53 to 138 | 0.95 | — |

We rewrote the SAS programs in R one at a time and checked their outputs cell by cell. We then used that R port to check ballast. It reproduced 355 of the 360 alternative analyses within deterministic tolerances, the five multiple-imputation analyses within Monte Carlo error, and all 553 deletions (Sullivan 2026a). The census values reported in this paper are those of the SAS run submitted to FDA. The randomization tests, the multiple-imputation refits and the MM robust regression depend on random draws or starting values, so their results differ slightly from one run to the next.

### 3.2 How we interpret the results

In Figure 1 each dot is an estimate from a refit. We compare it with zero and with the interval from the pre-specified analysis. The strip beneath shows the estimates when we leave out each patient or site group in turn. Figure 2 gives the p-values for the full census and Figure 3 gives them for the deletions alone. Figure 4 shows the primary estimate and its interval under each way of handling the contested records.

**Figure 1.**
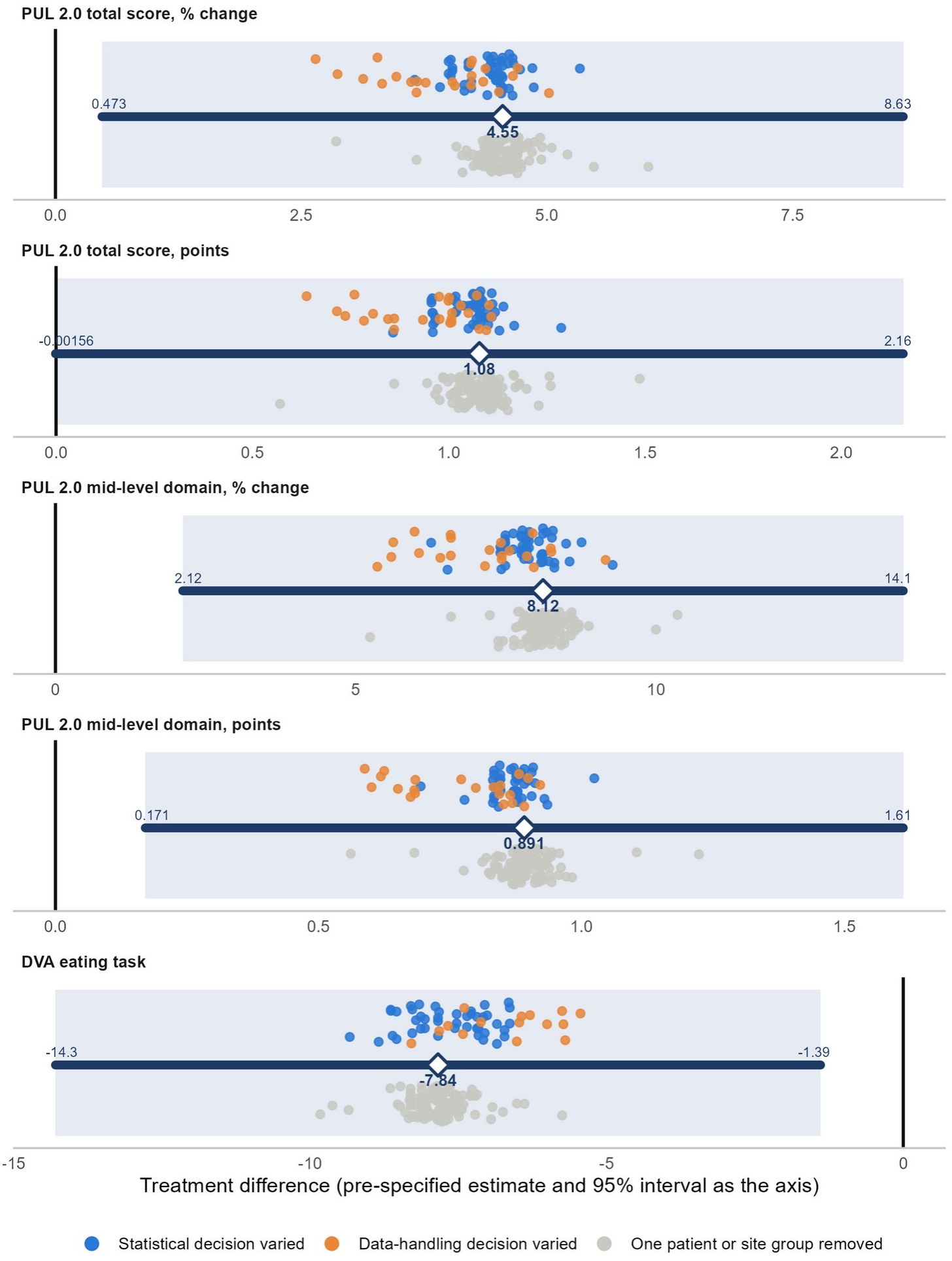
Estimates for the five upper-limb results. Each panel shows the pre-specified estimate and its 95% interval. Blue dots change a statistical choice; orange dots change how the data were handled. The strip beneath shows patient and pooled-site-group deletions. The ten rank tests give no estimate and are not drawn. In Figures 1 to 3 and S2, “DVA eating task” is hand-to-mouth function assessed with the DVA Eat 10 Bites task.

**Figure 2.**
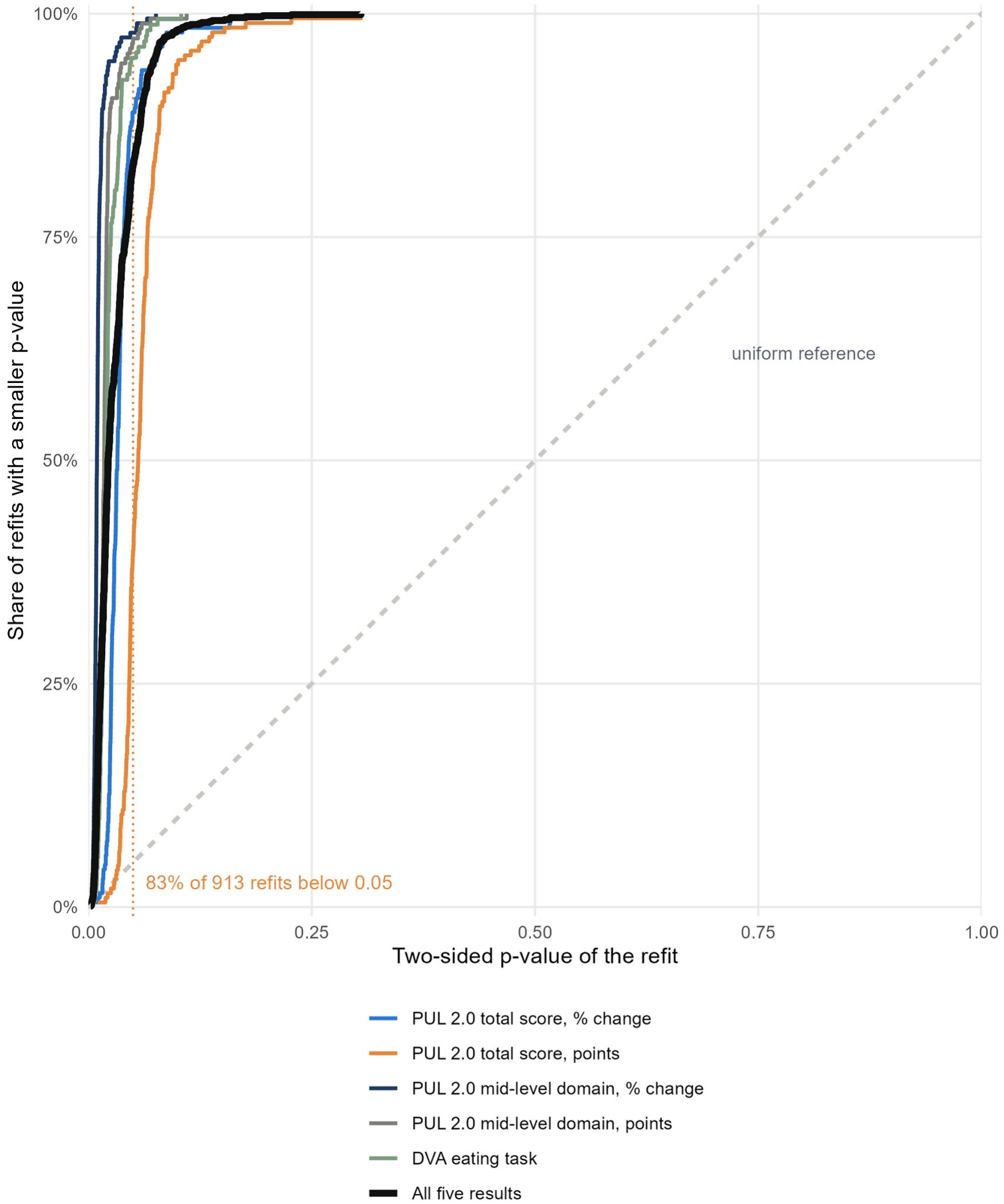
Cumulative distributions of the census p-values. At 0.05, the curves show the share below that threshold: 89%, 40%, 98%, 97% and 95% for the five results in Table 1, and 83% overall. The diagonal is a visual reference, not a null distribution for refits of the same trial.

**Figure 3.**
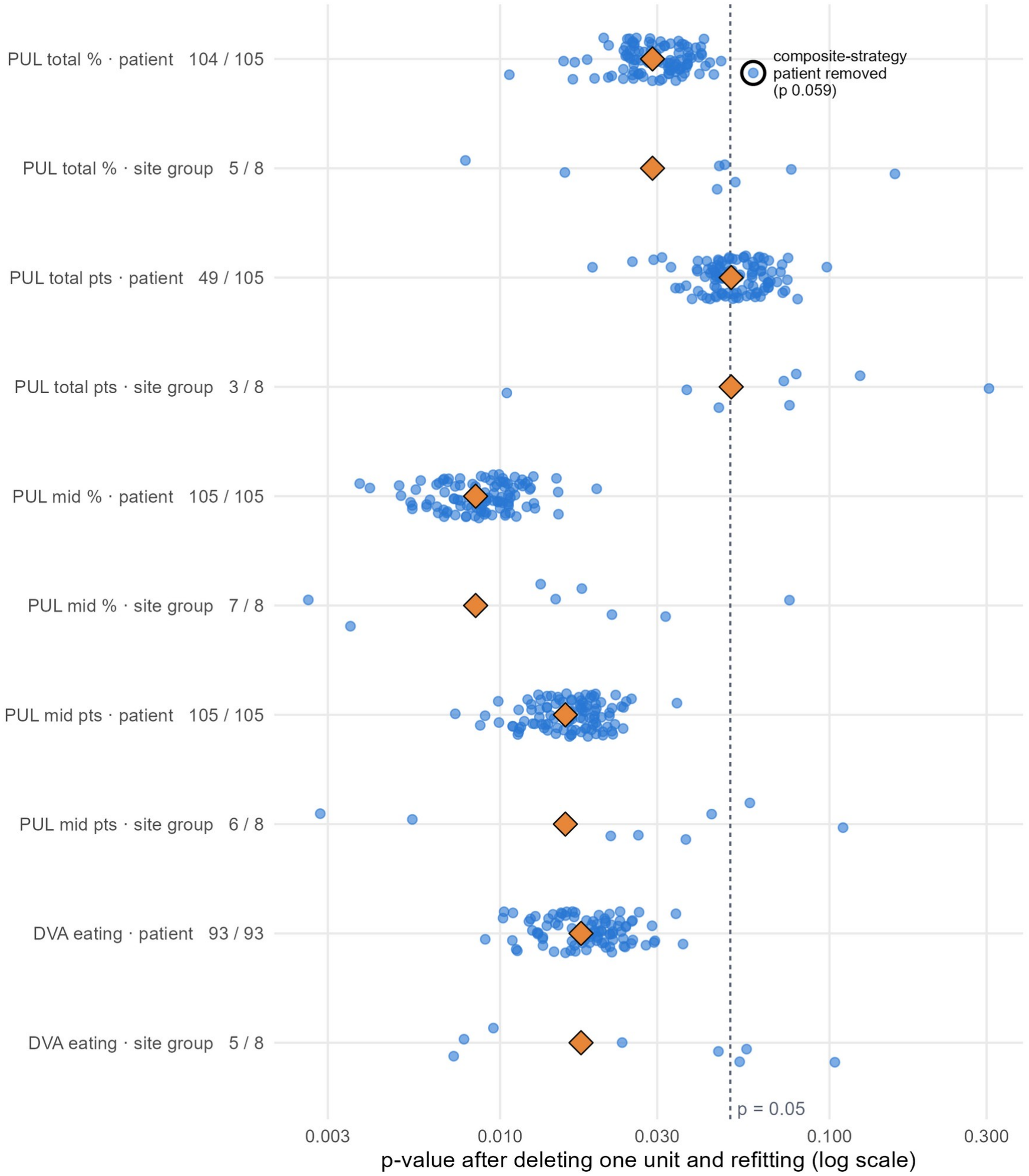
The p-value after removing each patient and each pooled site group in turn, log axis, one strip per result; the removal of the composite-strategy patient is ringed on the primary (p = 0.059).

**Figure 4.**
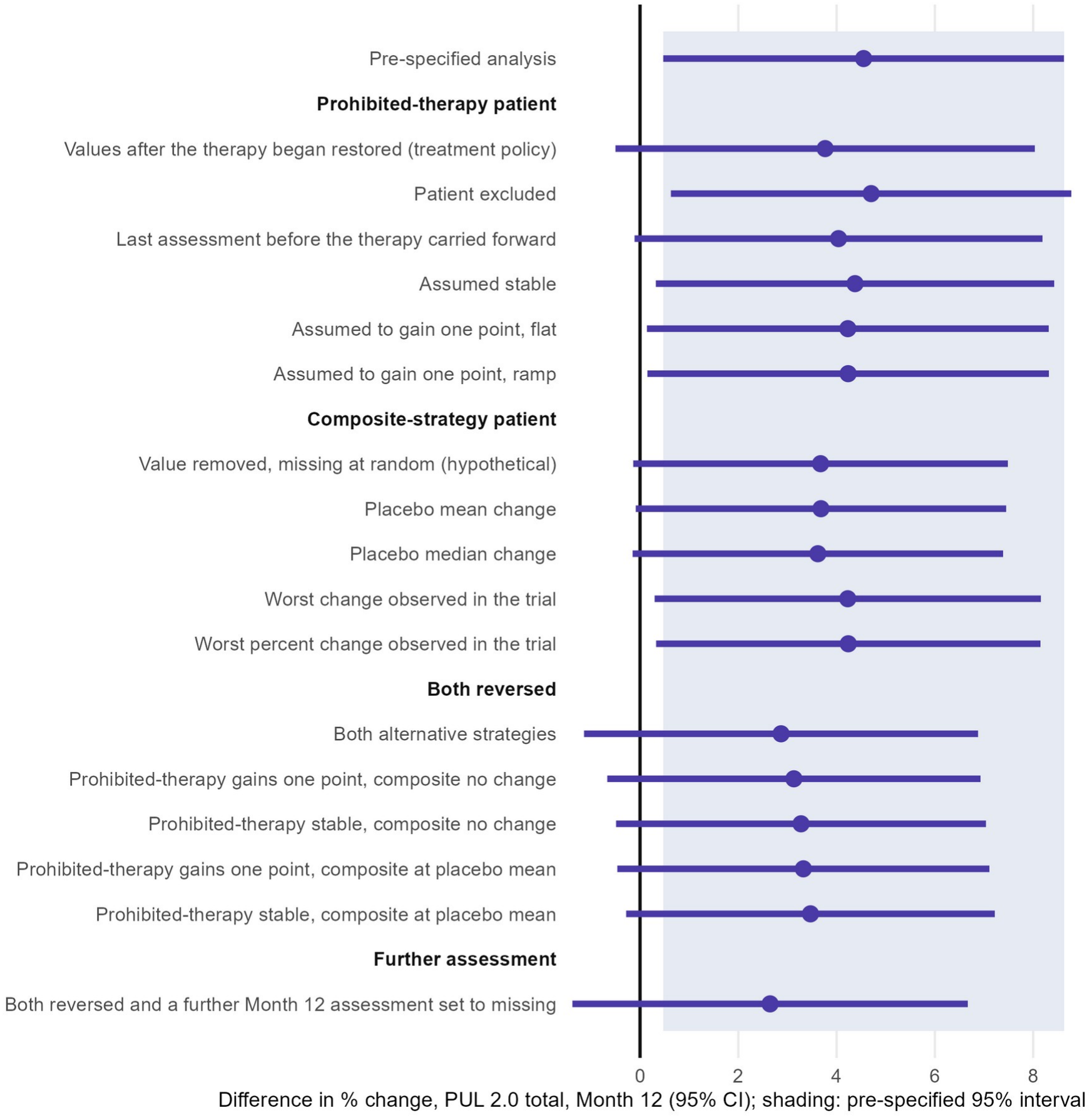
Primary estimates and 95% intervals under alternative handlings of the contested records. Six refits change the handling of the prohibited-therapy patient, five change the composite strategy, and five change both. The final refit also sets a further patient’s Month 12 assessment to missing. The pre-specified analysis is shown for comparison.

In the companion paper (Sullivan 2026a) we call a result fragile if a counted estimate leaves the pre-specified interval, sensitive if no estimate leaves but a p-value crosses 0.05, and robust otherwise. We separately flag a pre-specified p-value between 0.025 and 0.10 as marginal. Across the census, all five skeletal-muscle results are sensitive and none is fragile; the two PUL 2.0 total-score analyses carry the marginal flag, while the two mid-level analyses and DVA hand-to-mouth function lie below 0.025 (Table 2). Neither the sensitive label nor the marginal flag on the primary is unusual for a trial of about a hundred patients in a rare disease in which patients progress at different rates. In the companion paper’s design simulation (summarized in Section 5), which assumes a real treatment effect of this size, 29% of significant results were sensitive and 24% were marginal. Table 3 identifies the primary refits that crossed.

**Table 3.** The 21 refits of the primary that crossed 0.05, by source. Percent is the estimate as a share of the pre-specified 4.55. The hypothetical strategy for the composite-strategy patient and that patient’s removal give the same fit; the census counts them in their own families.

| Source | Refits | Estimate (% of pre-specified) | p |
|---|---|---|---|
| Alternative handling, prohibited-therapy patient | 2 | 3.77 and 4.04 (83, 89) | 0.083, 0.056 |
| Alternative handling, composite-strategy patient | 3 | 3.62 to 3.68 (80 to 81) | 0.055 to 0.060 |
| Both handlings reversed together | 5 | 2.87 to 3.47 (63 to 76) | 0.070 to 0.159 |
| Both reversed and the further Month 12 assessment set to missing | 1 | 2.65 (58) | 0.195 |
| Pooled site group removed (03, 04, 07) | 3 | 2.86 to 4.36 (63 to 96) | 0.052 to 0.158 |
| Composite-strategy patient removed | 1 | 3.67 (81) | 0.059 |
| Specification grid, baseline and treatment only | 2 | 4.02 (88) | 0.053 |
| Rank tests (van Elteren, Wilcoxon) | 2 | no estimate | 0.075, 0.078 |
| MM robust regression | 1 | 3.91 (86) | 0.077 |
| Baseline from the baseline visit alone | 1 | 4.06 (89) | 0.059 |

## 4. Results

### 4.1 The model from each version of the plan

We first fitted the model from each version of the plan to the same analysis data, with the two patients’ records handled as in the reported analysis, so that only the model differs from one row to the next (Figure 5; Table S3). The versions of the plan specify six different models, and version 3.0 has three interpretations, which differ in how the progression covariate enters the model. The eight resulting models gave nearly the same estimate: 0.96 to 1.15 points, a spread of 0.19 points, or about a third of a standard error. Every model favored deramiocel, and none moved the estimate outside the 95% interval of the reported analysis. The p-value ranged from 0.041 to 0.079. The reported analysis lies between the other two interpretations of version 3.0. On percent change, the primary scale of the final plan, all eight models gave p below 0.05. We then changed how the data were handled, one choice at a time.

**Figure 5.**
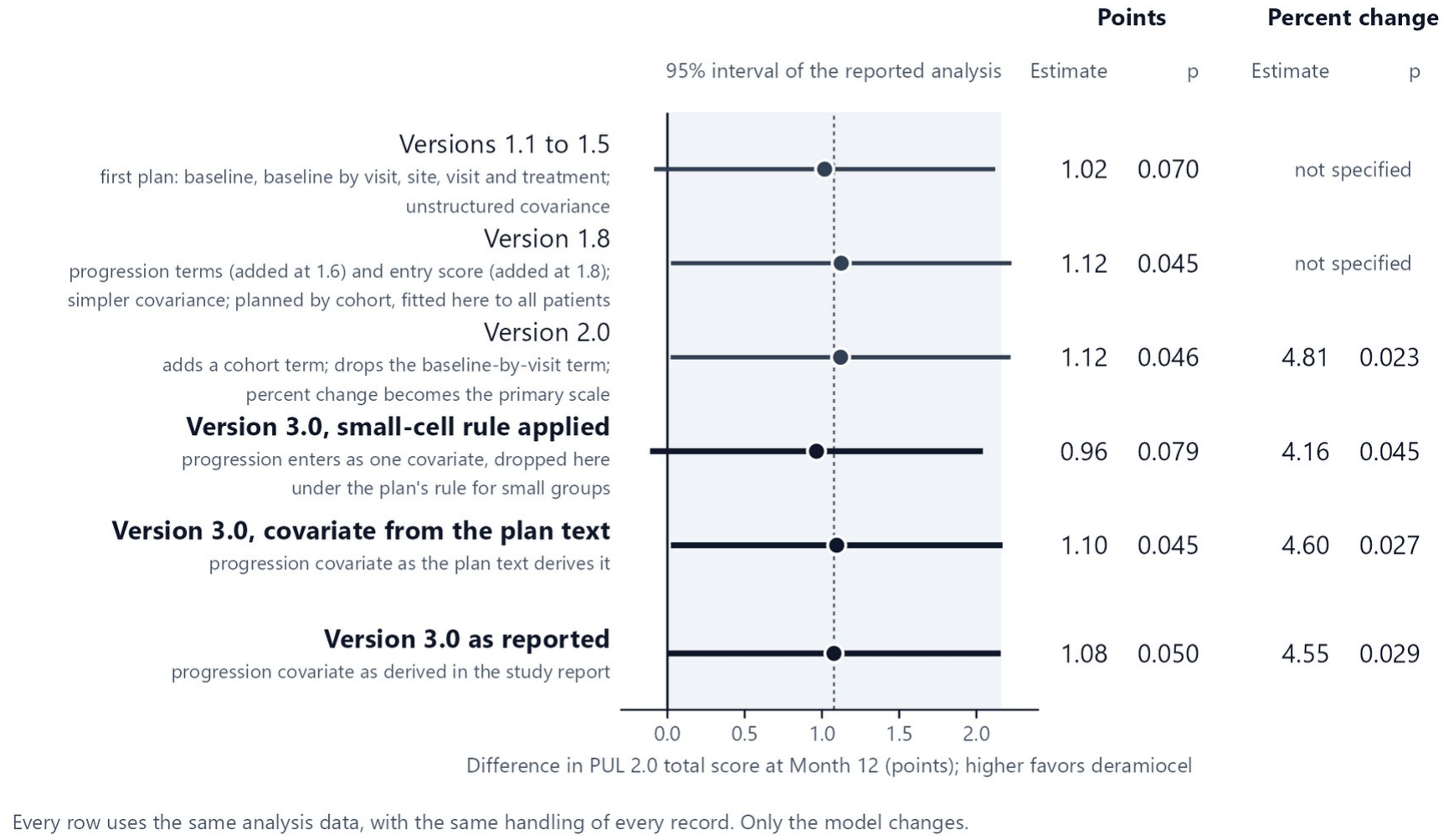
The treatment difference on the PUL 2.0 total score under each model the analysis plan specified at any stage, fitted to the same analysis data. The shaded band is the 95% interval of the reported analysis and the dashed line is its estimate. Versions 1.4 to 1.8 planned separate analyses of the two cohorts; their models are fitted here to all patients. Percent change was not specified before version 2.0. Versions 1.6 and 1.7 are in Table S3.

### 4.2 The primary endpoint

Of the 190 primary refits, 188 returned an estimate. All 188 favored deramiocel and stayed within the original interval of 0.47 to 8.63 percentage points (Figure 1). The seven covariance specifications gave 4.40 to 4.65 against the pre-specified 4.55. The 25 grid refits gave 88% to 100% of 4.55, the nine plan-version refits 98% to 107%, and the six alternative estimators 86% to 102%. The randomization test gave p = 0.029, the same as the model to three decimals. Leaving out one patient at a time gave 81% to 114% of the original estimate. Leaving out one pooled site group gave a wider range, 63% to 133%; each deletion removed 11 to 16 patients.

Fifty-one of 54 patients on deramiocel and 51 of 52 on placebo had a Month 12 value in the pre-specified analysis, counting the value assigned under the composite strategy. The pre-specified MMRM used available post-baseline assessments under a missing-at-random assumption. In the standard stress test, the four imputation assumptions gave estimates from 4.36 to 4.58 (p = 0.026 to 0.033; Figure S2). In the submitted tipping analysis, p stayed below 0.05 as we lowered the missing deramiocel values by up to 8 percentage points. At shifts of 9 to 12 points it ranged from 0.049 to 0.051, crossing and recrossing 0.05 rather than staying above it (Figure S1).

Of the 21 refits that took the primary p-value above 0.05, ten changed how we handled the two contested records (Section 4.3). One more combined changes to both handlings with setting a further patient’s Month 12 assessment to missing. That gave the lowest primary estimate, 2.65 percentage points (58% of 4.55; p = 0.195). Three crossings came from deleting pooled site groups and one from deleting the patient whose value was assigned under the composite strategy. The remaining six were two specifications with baseline and treatment only, two rank tests, MM robust regression and a change in how baseline was defined (Table 3).

We count the two rank tests among the 21 because they give p-values. Neither gives a treatment difference on the PUL scale.

### 4.3 The contested patients and the plan-version refits

For the patient who started a prohibited therapy, restoring the subsequent assessments gave 3.77 percentage points (p = 0.083); excluding the patient gave 4.70 (p = 0.024). Carrying the last pre-therapy assessment forward gave 4.04 (p = 0.056). Assuming the patient remained stable or gained a point gave 4.23 to 4.38 (p = 0.035 to 0.043). For the patient covered by the composite strategy, treating the assigned value as missing gave 3.67 (p = 0.059). Using the placebo mean or median change gave 3.68 and 3.62; assigning the worst observed change on either metric gave 4.23 and 4.24 (Figure 4).

Changing both rules at once gave the lowest of the 16 estimates: 2.87 percentage points (p = 0.159), or 0.72 points on the total score. It is the least favorable handling of these two records that we examined. The four other combinations, which used imputed values, gave 3.13 to 3.47 (p = 0.070 to 0.105).

Across all 16 alternatives, estimates ranged from 2.87 to 4.70 percentage points (63% to 103% of the pre-specified 4.55), all 16 favored deramiocel, and ten had p-values above 0.05.

In the census, the nine primary refits of the version 2.0 and 3.0 models were all significant (p = 0.016 to 0.038). The largest shift was about 0.15 pre-specified standard errors. All nine mid-level percent-change refits were significant. On total-score change in points, seven of nine had p below 0.05; the pre-specified p was 0.0503.

### 4.4 The total score measured in points

The same patients contributed to the total-score analysis in points, with the same model and handling of their data. The estimate was 1.08 points (95% CI −0.002 to 2.16; p = 0.0503). Here the crossings ran in the other direction: 77 of 193 refits took p below 0.05. These included 49 of 105 patient deletions, eight grid specifications, seven plan-version refits, four covariance choices, three site-group deletions, two estimators, two changes to the population or model terms, one contested handling and one missing-data refit. Estimates ranged from 53% to 138% of 1.08 points; none favored placebo or left the original interval. The randomization p-value was 0.052.

For percent change, we divide each patient’s change in score by that patient’s baseline. For change in points, we keep the change as measured. The patients and the scores are the same; using each person’s baseline as a denominator changes what we average.

### 4.5 The three other results

Three results started below the marginal band: the mid-level PUL score on percent change (8.12; p = 0.0084), the mid-level score in points (0.89; p = 0.0158) and DVA hand-to-mouth function (−7.84; p = 0.0176). For these results, 4 of 188 (98% significant), 5 of 180 (97%) and 8 of 162 (95%) refits, respectively, took p above 0.05. The crossings came from removing an entire pooled site group, from reversing both contested-record rules at once, and, on the mid-level percent change and the DVA task, from MM robust regression (p = 0.053 to 0.110). No covariance structure, covariate set, plan-version model, missing-data assumption, single-patient deletion or single-record contested change took any of the three over 0.05. Their largest shifts were 0.95, 0.91 and 0.74 pre-specified standard errors, respectively.

Leaving out pooled site group 03 took all four significant or nominally significant results above 0.05; leaving out group 04 did so for three. These groups follow the pooling rule of the analysis plan, which combines smaller sites by patient count until each group has at least 10 patients. How site entered the model made little difference to the primary result: leaving the site term out gave 4.39 to 4.45 percentage points (p = 0.023 to 0.034), and fitting site as a random effect gave 4.49 (p = 0.029). Their removal changed the estimates and their precision, but no estimate reversed direction or left its original interval.

### 4.6 Across the five results

Across all five results, 903 of 913 refits returned estimates. Each favored deramiocel and stayed inside its reference interval (Table 2). Estimates ranged from 53% to 138% of the corresponding pre-specified value; the largest shift was 0.95 pre-specified standard errors. On the four significant or nominally significant results, 38 of 720 refits took p above 0.05. Twenty involved the contested handlings or the combined refit, nine removed a site group, one removed a single patient and eight were other analyses (p = 0.053 to 0.078). On total-score change in points, 77 of 193 crossed the other way. Figure 2 shows the full distribution of the p-values.

## 5. What a trial of this size looks like under this test

The design study in the companion paper asks how often a re-analysis would cross 0.05 if the true treatment difference were 4.55 percentage points (Sullivan 2026a, Table 4). The simulated trials had four visits, residual SD 10, correlation 0.6 and 3% dropout per visit, with the pre-specified covariance structure and degrees-of-freedom method. We simulated 100 trials per cell. At 50 per arm, 55% were significant. Of those significant trials, 29% had a crossing under the model-choice and patient-deletion families, and 18% lost significance when one patient was removed. Across the full 1,000-trial design study, no counted estimate from a significant result left its original interval.

The 18% is a proportion of simulated trials in which the primary result was significant under an assumed effect of 4.55. We did not select trials with p = 0.029 or calculate the probability of replication (Goodman 1992). In HOPE-3, percent change and change in points started on opposite sides of 0.05. That alone does not establish a difference between the two results (Gelman and Stern 2006).

In a separate simulation, one site carried the effect or an omitted baseline covariate accounted for the difference between arms. Most significant trials in those settings had an interval exit when we removed the site or included the covariate (Sullivan 2026a). In HOPE-3 no pooled-site deletion produced an exit, and changing the covariates moved the primary estimate by at most 0.27 pre-specified standard errors. The simulation gives an example of what an influential refit can look like; absence of an exit does not rule out a problem the refits did not address.

## 6. Discussion

We re-analyzed five upper-limb results from HOPE-3 in 913 ways. Every re-analysis with an estimate (903 of 913) favored deramiocel, and every estimate stayed within the 95% confidence interval of the pre-specified analysis. On the total score measured in points, 159 of 191 re-analyses with an estimate gave a difference of at least one point. Most of the re-analyses that lost significance on the primary endpoint either changed how two patients’ records were handled or removed a tenth or more of the patients at once.

Changing the covariance structure seven ways gave a primary estimate between 4.40 and 4.65 percentage points, and the nine plan-version refits in the census gave estimates within 7% of the original 4.55. Five of the 55 changes to the statistical analysis took p above 0.05; two of those were rank tests. When we changed how we used the data, 12 of 22 refits took p above 0.05.

Two records were questioned during review. For the patient who started a prohibited therapy, we put the later assessments back in. For the patient covered by the composite strategy, we treated the assigned value as missing. With both changes, the difference was 2.87 percentage points (95% CI −1.14 to 6.88; p = 0.159), about a third smaller than 4.55. A reader who prefers those assumptions has that estimate and interval to work with. All 16 ways of handling the two records still favored deramiocel. The census gives us little reason to think the original handling accounted for which arm did better.

Leaving out one pooled site group removes 11 to 16 of the 105 patients in the primary analysis, about 10% to 15% of the sample. If each patient contributed the same information, the standard error would increase by about 6% to 9%. With the estimate and degrees of freedom unchanged, that alone would take p from 0.029 to about 0.04. When we left out group 03, the estimate fell from 4.55 to 2.86 percentage points and the standard error fell from 2.06 to 2.01. For this group, the smaller estimate explains why the primary p-value crossed. Leaving the group out took all four significant or nominally significant results above 0.05. The refits cannot tell us why this group differed.

The same patients contributed to both analyses of the PUL total score. For percent change, p started at 0.029 and leaving out one particular patient took it above 0.05. For change in points, p started at 0.0503 and leaving out any one of 49 patients took it below 0.05. Those 49 crossings do not give us 49 more pieces of evidence for treatment. By the same reasoning, the one crossing on percent change is little basis for saying that one patient produced the benefit.

We saw single-patient crossings in the design study even though we put a treatment effect into the simulation. With a difference of 4.55 percentage points and 50 patients per arm, 18% of trials with a significant primary result lost significance when we removed one patient. That percentage applies to trials run under those assumptions.

We ran the standard plan from the companion paper on the same five results (Figure S2; Table S2). Of its 689 counted refits, none reversed direction or left the original interval. On the primary endpoint, 7 of 141 refits crossed 0.05; on total-score change in points, 63 of 141 crossed below 0.05; and on the two mid-level analyses and DVA hand-to-mouth function, the only crossings (1 of 140, 2 of 140 and 3 of 127) came from removing a pooled site group. The submitted census also included the plan-version refits and the handlings questioned during review. We ran both sets of analyses after unblinding. A team planning another trial can specify its refits and counting rule before unblinding and report separately any analyses first requested at public review.

*Limitations. The analyses were carried out by the sponsor’s statistician (AJS), working with the sponsor’s data after the result was known. The numbers were checked against the submitted analyses within the sponsor. There was no external verification. The census takes the trial data and the analysis plan as given; it does not examine trial conduct. The census covers the upper-limb results and the decisions we examined; it does not address the cardiac endpoint, responder analyses or comparisons between randomization cohorts. All refits share the same patients. Agreement cannot rule out a bias they share, and staying inside a wide interval does not establish that a benefit is clinically important. Those questions require evidence beyond this census*.

None of the five upper-limb results in HOPE-3 was fragile. The estimates of benefit changed little across statistical models, missing-data assumptions and versions of the analysis plan. Statistical significance changed more. On the two total-score analyses, which started near p = 0.05, re-analyses crossed it. On the mid-level domain and the DVA task, p stayed below 0.05 unless a pooled site group was removed, both patients’ records were changed together or, on two of the three results, the model was replaced by a robust regression. These re-analyses cannot show that deramiocel works; they show that the size of the estimated benefit did not depend on the analysis choices questioned at review.

## Supporting information

Table S1 Census

Table S2 Standard Stress Test

Table S3 Plan Models

## Acknowledgments

We thank the HOPE-3 patients and their families, the investigators, the clinical, regulatory, data management and programming staff who supported the Biologics License Application amendment, and the authors of mmrm and rbmi.

## Disclosure of interest

AJS, NJH and BG are employees of Capricor Therapeutics, the sponsor of HOPE-3, and hold stock options in the company. Capricor Therapeutics conducted the analyses and reviewed the manuscript before submission. The robustness investigation was carried out in response to questions raised during the FDA regulatory review of the deramiocel Biologics License Application.

## Funding

This work was supported by Capricor Therapeutics; no external grant was obtained.

## Ethics

HOPE-3 (NCT05126758) was approved by the institutional review board at each participating site and written informed consent was obtained from every patient or legal guardian before enrollment (McDonald et al. 2026). The present work is a secondary analysis of the trial data within the sponsor, under the sponsor’s data governance; it involved no new data collection and no new contact with patients.

## Declaration of generative AI use

AJS wrote the manuscript and used Claude (Anthropic), under his direction, to help with grammar and wording. Claude was also used to write code for the R port of the SAS analyses and for the ballast package, and to compare the R output with the SAS output. Generative AI was not used to design the robustness analysis or to analyze or interpret the HOPE-3 data. All AI-assisted text and code were reviewed and tested by the authors, who take responsibility for the content. The R software was checked against the independently reviewed SAS analyses submitted to FDA.

## Author contributions (CRediT)

Adam J. Sullivan: conceptualization, methodology, software, formal analysis, investigation, writing (original draft), writing (review and editing), visualization. Nathaniel J. Hogan: validation (independent verification of the SAS robustness census against which the software was validated), investigation (preliminary analyses for the original HOPE-3 robustness report), writing (review and editing). Bishoy Garis: validation (QC of all numbers cited in paper vs regulatory filing), writing (review and editing).

## Data availability

The HOPE-3 patient-level data are not available. The census was reproduced in R with the ballast package (Sullivan 2026b); the current release, 0.7.4, is on CRAN (https://CRAN.R-project.org/package=ballast, doi:10.32614/CRAN.package.ballast) and on GitHub at https://github.com/Sullivanstatistics/ballast, archived on Zenodo under the concept DOI 10.5281/zenodo.23427833, and reproduces the 0.7.3 release (commit 28be8fb) with which the standard stress test was run. The supplement holds the census table for the five results with patient labels masked (Table S1), the family tables of the standard stress test (Table S2), and the fits of the model from each version of the analysis plan to the same data (Table S3).

## Supplementary figures and tables

**Figure S1.**
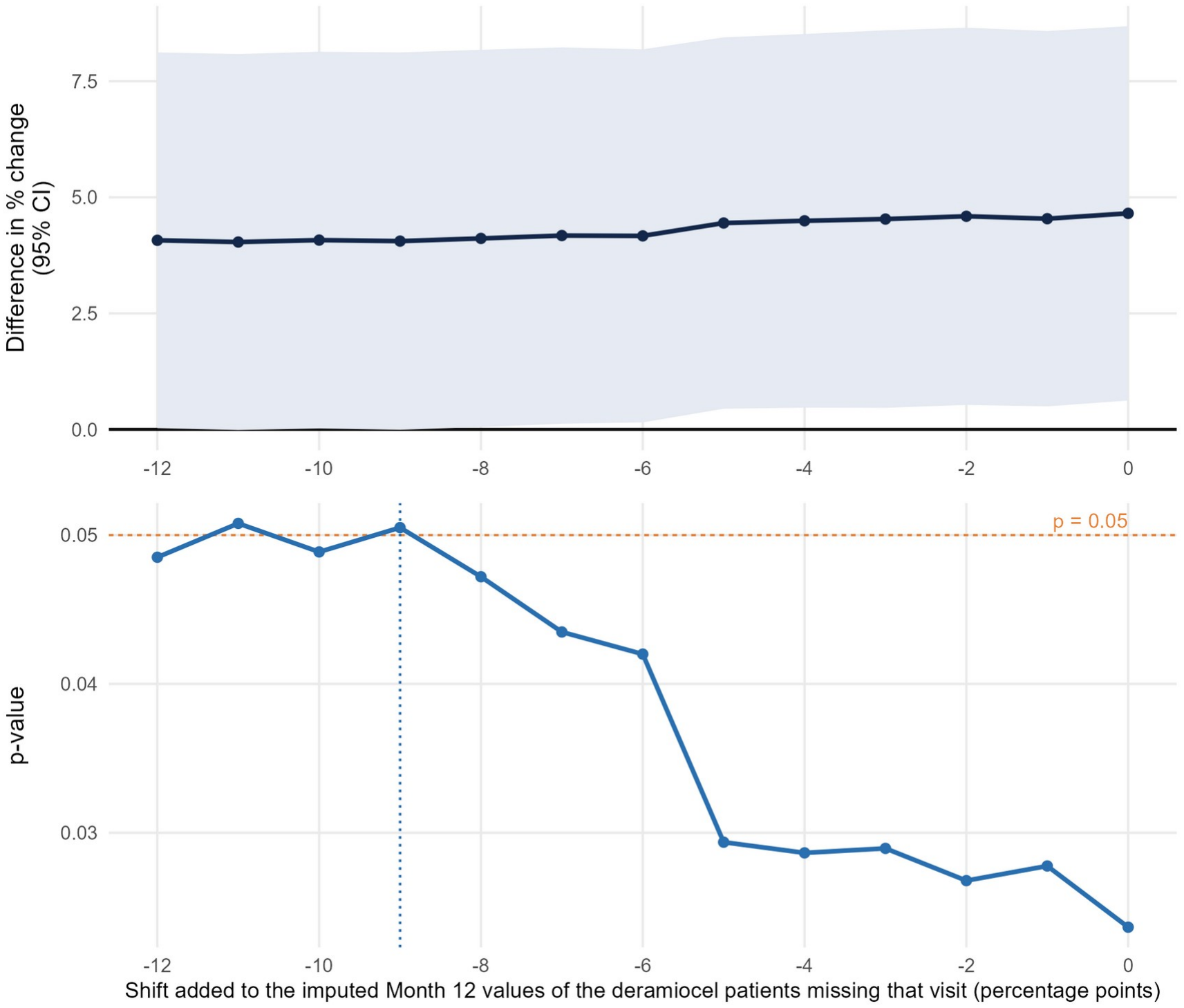
The submitted tipping analysis for the primary endpoint. Each step lowers the imputed Month 12 values for deramiocel patients missing that visit. The p-value first reaches 0.05 at a downward shift of 9 percentage points; it does not stay above 0.05 at every larger shift.

**Figure S2.**
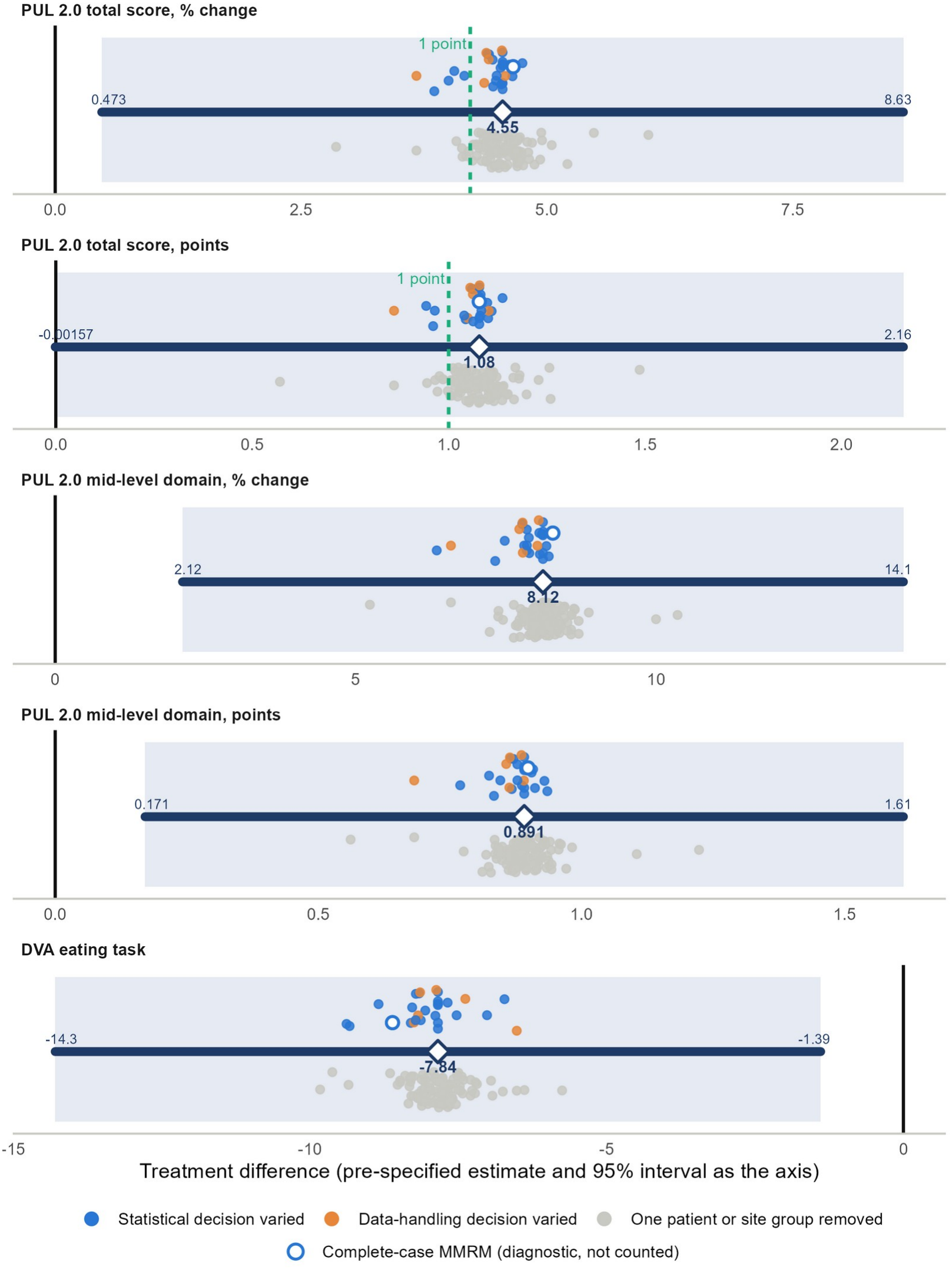
The standard stress test of the companion methods paper on the same five results, 689 refits, drawn as in Figure 1.

**Table S3.** The model from each version of the analysis plan fitted to the same analysis data (105 patients, 413 post-baseline assessments), with the two contested records handled as in the reported analysis. Versions 1.1 to 1.5 specify the same model; versions 1.4 to 1.8 planned separate analyses of the two cohorts and are fitted here to all patients with no cohort term. Versions 1.6 and 1.8 are shown with Kenward-Roger degrees of freedom; their plan texts also name the sandwich standard error, which gives p = 0.040 for version 1.6 and p = 0.047 for version 1.8 on change in points. Percent change was not specified before version 2.0.

| Model | Points: estimate | Points: 95% interval | Points: p | Percent change: estimate | Percent change: 95% interval | Percent change: p |
|---|---|---|---|---|---|---|
| Versions 1.1 to 1.5 | 1.018 | −0.087 to 2.122 | 0.070 | 4.20 | 0.10 to 8.30 | 0.045 |
| Version 1.6 | 1.155 | 0.049 to 2.261 | 0.041 | 4.80 | 0.64 to 8.95 | 0.024 |
| Version 1.7 | 1.151 | 0.014 to 2.289 | 0.047 | 4.77 | 0.53 to 9.00 | 0.028 |
| Version 1.8 | 1.125 | 0.023 to 2.227 | 0.045 | 4.67 | 0.54 to 8.80 | 0.027 |
| Version 2.0 | 1.121 | 0.021 to 2.221 | 0.046 | 4.81 | 0.66 to 8.97 | 0.023 |
| Version 3.0, small-cell rule applied | 0.965 | −0.112 to 2.042 | 0.079 | 4.16 | 0.09 to 8.23 | 0.045 |
| Version 3.0, covariate from the plan text | 1.096 | 0.023 to 2.169 | 0.045 | 4.60 | 0.55 to 8.66 | 0.027 |
| Version 3.0 as reported | 1.078 | −0.002 to 2.157 | 0.050 | 4.55 | 0.47 to 8.63 | 0.029 |

Supplement: the census table for the five results with patient labels masked (Table S1); the family tables of the standard stress test (Table S2); the model from each version of the plan fitted to the same data (Table S3).

## Notes

### Clinical Trial

NCT05126758

### Summary of Updates

Update online facing abstract to reflect pdf changes in v2. Also updated the online facing competing interests to match the pdf version as well.

